# Behaviour change techniques and behavioural outcomes in wearable activity tracker use: A diary study

**DOI:** 10.64898/2026.12.22.26371299

**Authors:** Gabrielle Humphreys, Plamen Draganov, Sam Jensen, Ashley Gluchowski, Phillip M. Gray

## Abstract

Wearable activity trackers (WATs) are widely used to promote physical activity, yet little is known about which behaviour change techniques (BCTs) users experience in everyday use, or what behaviours these BCTs prompt. This study aimed to identify the BCTs WAT users experienced, the outcomes they resulted in, and to explore how these BCTs and outcomes co-occurred.

Twenty-one adults who had used a WAT for at least three months completed a seven-day diary describing how their WAT affected their behaviour. Entries were analysed using qualitative content analysis and BCTs were coded by three researchers independently.

A total of 876 were coded across 17 BCTs from five BCTO groups. Self-monitoring of behaviour was the most common (23.17%) and was reported by all participants, followed by attending to discrepancy between current behaviour and goal (14.73%), and reviewing behaviour goal plans (14.38%). Participants reported 518 behavioural outcomes across 10 categories. Physical activity (34.94%) and exercise (19.50%) were the most common outcomes, followed by rest, scheduling, calorie consumption, and communication. The same BCTs co-occurred with both increases and reductions in activity and some outcomes were potentially counterproductive, including compensatory eating and behaviour shaped around device metrics.

To conclude, WATs shape more than physical activity and can be viewed as lifestyle tools. Behaviour change appeared to be enacted by users and facilitated by devices, outcomes appeared to be triggered by the WAT data displayed and users’ interpretation of that data, rather than the BCT itself. Guidance on recommended WAT use is needed to help users gain the benefits WATs can have on health enhancing behaviour while limiting unintended, potentially negative outcomes.

**Author summary:** Wearable activity trackers are growing in popularity and are viewed as physical activity tools, but we know little about how these devices change what people do. We asked 21 adults who regularly wore a tracker to keep a diary for one week, noting each time their device affected their behaviour and how. We then identified the techniques the devices used to influence behaviour and the behaviours that followed. We found that trackers shaped far more than physical activity. People also used them to decide when to rest, how much to eat, when to drink water and how to organise their day. The same features could push people to do more or encourage them to rest, depending on what the data showed and how they interpreted it. Our findings suggest that guidance on how to use these devices could help people gain their benefits while avoiding unintended effects.

## 1. Introduction

Regular physical activity has extensive health benefits, reducing the risk of non-communicable diseases, poor physical and cognitive function, mental ill-health, frailty, falls, and early mortality [1]. It is recommended for adults to complete 150 minutes of moderate intensity exercise per week, 75 minutes of vigorous intensity exercise per week, or an equivalent combination, yet despite the known benefits, globally 80% of adolescents and 27% of adults do not meet physical activity recommendations [2]. Branded as ‘the future of healthy ageing’, wearable devices have the potential for physical activity promotion, alongside other healthy behaviours such as sleep, stress, and energy management, via their provision of real-time biomarker monitoring and feedback provision [3]. Furthermore, the NHS have committed to making wearables a standard part of ill-health preventions by 2035 [4].

Wearable activity trackers (WATs) are portable electronic devices that allow continuous self-tracking of health information, resulting in users experiencing a quantified self [5,6]. The most common type of WATs are smartwatches – embedding calling and messaging features into a wrist device, with 454 million smartwatch users estimated worldwide [7] - although WATs may also be rings, chest straps, wrist straps, or watches without smartphone features. Typical feedback content is around step count, sleep, heart rate, and physical activity performance, but expands beyond movement metrics to stress levels, meditation prompts, and menstrual tracking in some devices [8].

Furthermore, smartwatches are known for their glanceability with low access time but high access frequency [9], while other WATs opt for no screen, requiring a user to access an application via their mobile phone. Quantitative research in this domain examines WATs through the lens of behaviour change interventions, reporting outcomes of physical activity promotion. In their umbrella review of 39 systematic reviews and meta-analyses analysing data from over 160,000 participants, Ferguson et al. [10] found that interventions using activity trackers (including WATs) were associated with an average increase of 1,800 steps, 40 minutes of walking, and six minutes of moderate-to-vigorous physical activity (MVPA) per day, alongside a reduction of approximately 1 kg of body weight. Several reviews reported improvements in aerobic capacity, waist circumference and BMI [10].

While examining behavioural outcomes provides valuable understanding of intervention effects, examining the mechanisms behind this behaviour change is essential for understanding how interventions produce these outcomes. In turn, this can inform future evidence-based intervention development with improved behavioural outcomes for users [11,12]. WATs appear to change behaviour by increasing users’ motivation, which may be reflective or automatic [13,14]. This motivation may stem from healthy goals or from avoiding negative WAT feedback, with pressure, stress and guilt reported [15]. While the COM-B model [14] – consisting of capability, opportunity and motivation – has been applied to WATs above, the examination of applying Behaviour Change Techniques (BCTs) to WAT use allows for a more granular level of analysis, and in turn, intervention insight.

BCTs are active components of interventions in their smallest form, which are observable, replicable, and on their own can change behaviour [16]. The BCT Taxonomy v1 [17] provides an overview of 93 individual defined items which are hierarchically structured across 16 categories. BCTs involved in physical activity have commonly been examined. In their systematic review and meta-analysis, Tang et al. [18] identified information about social, environmental and emotional consequences (items 5.3 and 5.6) were associated with significantly higher effect sizes. Carrara et al. [19] performed similar methods, identifying behavioural practice and rehearsal (item 8.1) as a significant moderator of physical activity effects in face-to-face interventions, and goal setting (behaviour) (item 1.1), goal setting (outcome) (item 1.3), graded tasks (item 8.7), social incentive (item 10.5) and self-monitoring of behaviour (item 2.3) in digital interventions. Whatnall et al. [20] also identified material reward (item 10.2), valued self-identity (item 13.4) and habit formation (item 8.3) were techniques with highest physical activity increase. Although, no significant relationship was found between BCT types or numbers and intervention effectiveness, suggesting BCT presence alone may not equal user interaction. Further insight may be gained from user perspectives on BCTs present in interventions – an approach the current study adopted.

Existing literature has examined BCTs within WATs with limited depth. Typically, content analyses have been conducted via authors with dichotomous coding of whether an item has been present, resulting in a list of techniques embedded in WATs. Currently, researchers have either used the BCT Taxonomy v1 (BCTTv1) [17,21–23] or the CALO-RE taxonomy [24–26] to code items. The CALO-RE taxonomy was predecessor to the BCTTv1, specifically developed for health eating and physical activity promotion techniques and containing only 40 items [24]. Authors examining BCTs present in WATs all identified most common BCTs of feedback on behaviour, self-monitoring, and goal setting (behaviour) [21–23]. Other commonly used BCTs across these three studies were; environmental change [21], emphasis of discrepancy between current and goal behaviour [21,23], biofeedback, action planning and review behaviour goal [23]. All three studies highlighted a difference in BCT items and frequencies across brands. Given rapid technological advancement in the field of wearables, these findings may be out of date.

While these findings outline WAT features, BCTs were examined in an artificial setting by designated researchers rather than genuine WAT users. Given our limited attention and busy daily lives, gaining insight into BCTs present from genuine WAT users would be beneficial. Dunn and Robertson-Wilson [27] gained this perspective into BCTs, exploring participants’ interaction with techniques leading to physical activity promotion upon the specific Fitbit Flex device. Here, participants reported highest importance over feedback on behaviour (item 2.2), self-monitoring of behaviour (2.3), and goal setting (behaviour) (1.1). Standing as the first study to our knowledge which has gained user perspectives into BCTs within WATs, this provides insight into user preferences and mechanisms behaviour WAT-led physical activity promotion. Although, the narrow focus of a single Fitbit device may limit insight given BCT items differ between WAT brands and models [21–23]. Furthermore, WAT use is often an automated behaviour, in which users may not reflect on BCTs naturally [15] meaning questionnaire-based ranking of importance may be inappropriate. Finally, existing literature has not gained participant information on how present BCTs have impacted their behaviour.

Following the extensive use of the BCTTv1, an updated BCT taxonomy has recently been developed – named the Behaviour Change Technique Ontology [28]. The new ontology consists of 281 BCTs across 20 higher-level groups, allowing for more in-depth coding of items, and in turn, further insight into mechanisms behaviour change. Following ontology development, formal comparisons between the BCTO and BCTTv1 have been shared [29], online educational sessions have been launched, and the first studies using this developed taxonomy have been published [30–32]. However, to our knowledge, no literature has yet applied the BCTO to WATs, and its application to digital interventions remain limited [33].

Therefore, the current study examined WAT user experiences of BCTs using the BCTO via diary entries over a seven-day period, posing the research question of; what BCTs are experienced by WAT users and how do these BCTs impact user behaviour?

The current study had the following objectives;

1. To identify the behaviour change techniques prompted by a WAT which led to a change in behaviour.
2. To identify the behavioural outcomes WAT use prompted.
3. To examine the co-occurrence between BCTs and their resulted outcome.

## 2. Methods

### 2.1 Ethics statement

Ethical approval was gained from the University of Salford ethics board in November 2025; reference 9349. Following this, recruitment occurred from February 2026 to July 2026. Digital informed consent was obtained prior to any diary sheets being sent to participants.

### 2.2 Design

The study used a mixed-methods observational design, performing content analysis and frequency analysis on diary entries over a 7-day timeline.

### 2.3 Procedure

Participants were recruited via convenience sampling, with posters displayed online (LinkedIn) and physical posters (the campus of a Northern university). Snowball sampling occurred via online recruitment posts being shared. Interested participants either scanned a QR code on the poster which prompted them to insert their email address on a Microsoft Form (an online survey platform) or manually emailed the lead researcher. Participants were then sent a study information sheet and example completed diary sheet. After encouragement to reflect on study participation and an opportunity to ask any queries to the research team, participants signed a consent form electronically. Participants were sent a questionnaire link via JISC to complete demographic information and received a digital diary to email to complete. Participants were encouraged to complete the diary to the best of their ability for a seven-day period. If participants forgot to enter data, they were instructed to continue the next morning until seven days were completed.

Participants were automatically contacted 4 and 9 days following diary provision via email, welcoming any queries and encouraging data completion. If no diary was completed 14 days after beginning, participants were sent one further email welcoming them to continue but also providing debrief information. After diary completion, participants were asked to return diary entries via email.

### 2.4 Participants

The inclusion criteria was; individuals aged 18+ years who have used a WAT consistently (allowing for brief charging periods) for a minimum of three months to alleviate device novelty from impacting data [8]. All WAT types and brands were eligible, although examples brands on recruitment materials were Garmin, Coros, Fitbit, Apple, Samsung and Google Pixel, Oura and Whoop. No restrictions were placed on physical activity participation, or other demographics.

Sample adequacy was assessed using the concept of information power, whereby the more information a sample holds relevant to the study aim, the fewer participants are needed [34]. The present study had a focused aim, a specific sample of experienced WAT users, and was guided by the established BCTO. Each participant also provided repeated, open-ended diary entries over seven days, generating rich data. While the only comparable study of user perspectives on WAT BCTs recruited a larger sample (N=28), participants completed a single survey on perceived frequency and importance [27], whereas the diary method used here captured multiple accounts of WAT use from each participant across a week of everyday life.

### 2.5 Materials

A diary form and completed example were provided to participants (see supplementary materials). Diaries entries included the date and time of input, alongside three questions: what behaviour has been affected? What aspect of your WAT affected this? How has your WAT effected this behaviour? There was then an open textbox following each entry labelled for participants to add any extra comments on their experience or thoughts. Participants completed a demographic questionnaire alongside this diary via JISC which asked their age (years prompted in open text box), gender (select from male, female, prefer to self-describe, prefer not to say), ethnicity (select from Asian or Asian British, Black, Black British, Caribbean or African, Mixed or multiple ethnic groups, White, Other ethnic group), WAT brand (open text box), WAT model (open text box), and duration of owning a WAT (years and months prompted in open text box). A final question asked participants to write a memorable word for potential data identification and removal. This was not requested by any participants.

### 2.6 Data analysis

A qualitative approach was taken in the current study, performing a content analysis on diary entries. Deductive coding was performed to identify BCTs present in diary entries. BCTs were coded by three authors (GH, PG, PD) using the BCTO [28]. All authors had completed the BCTTv1 online training course, and subsequent educational online sessions for the BCTO. Diaries were coded independently. Authors coded BCTs onto a Microsoft Excel spreadsheet. The file had space to leave notes around decision making and certainty. Coding was then compared, with kappa scores calculated, and disagreements noted.

Any disagreements were first discussed between the three individuals. If a disagreement remained AG acted as independent chair. Frequency counts were then performed to summarise BCTs present within diary entries. Quotations from diary entries were selected to add further context to these frequency counts. Quotations were selected to clearly illustrate each BCT and outcome category, prioritising entries typical of how each code appeared, while drawing on as many participants as possible.

Outcomes of behaviour were categorised inductively. GH first coded broad behavioural outcomes, before organising codes into related groups. SJ examined coding for appropriate organisation, potential overlap, and provided feedback. From this, behavioural outcome coding categories were formed. AG acted as independent chair to resolve any disagreements.

## 3. Results

### 3.1 Data overview

While 39 participants were sent diary sheets via email, 21 participants returned their diary to the research team. Of the 21 participants, 15 were female and 6 were male, and age ranged from 21 to 65 years (presented in five-year bands to protect anonymity). Participants were from a range of ethnic backgrounds, with the majority reporting as White (White British = 12, White mixed = 2, White Welsh = 1, and White European = 1). Participants reported using five brands of smartwatches (Garmin n = 7, Apple n = 5, Fitbit n = 4, Coros n = 3 and Samsung n = 2) with device using use ranging from six months to twelve years (M = 5.31 years, SD = 3.67). See Table 1 for full participant characteristic information.

**Table 1.** Participant characteristics.

| Participant | Age range | Gender | Ethnicity | Current WAT | Duration of WAT use |
|---|---|---|---|---|---|
| 1 | 51-55 | Female | Black British | Garmin Vivo 4 | 3 years |
| 2 | 46-50 | Female | White mixed | Fitbit Sense 2 | 6 years |
| 3 | 18-20 | Female | White British | Apple Watch SE 40mm | 3.5 years |
| 4 | 46-50 | Female | White British | Samsung Watch 7 | 11 months |
| 5 | 21-25 | Female | White British | Samsung Galaxy Fit3 | 6 months |
| 6 | 26-30 | Male | White British | Garmin Fenix 5 | 8 years |
| 7 | 56-60 | Female | Hispanic | Fitbit Sense (model unknown) | 7 years |
| 8 | 31-35 | Female | White British | Garmin Forerunner 255S | 3 years |
| 9 | 41-45 | Female | White British | Apple Watch (model unknown) | 6 years |
| 10 | 26-30 | Male | Black British | Coros Pace 3 | 4 years |
| 11 | 31-35 | Male | White mixed | Garmin Epix 2 | 3.5 years |
| 12 | 41-45 | Female | White British | Garmin Fenix E | 11 years |
| 13 | 36-40 | Male | White British | Apple Watch series 9 | 11 years |
| 14 | 61-65 | Male | White Welsh | Coros Pace | 2 years |
| 15 | 31-35 | Female | White British | Garmin Fenix 7s | 12 years |
| 16 | 26-30 | Female | White British | Fitbit Versa 4 | 2.5 years |
| 17 | 36-40 | Male | Indian | Coros Pace Pro | 10 years |
| 18 | 26-30 | Female | Asian British | Garmin Forerunner 265 | 3.5 years |
| 19 | 26-30 | Female | White British | Fitbit Charge 6 | 2 years |
| 20 | 46-50 | Female | White European | Apple Watch 10 | 10 years |
| 21 | 26-30 | Female | White British | Apple Watch SE (2<sup>nd</sup> Generation) | 2 years |

### 3.2 Coding reliability

Original BCT coding showed reasonable internal consistency; Cohen K = .84 between GH and PG, .94 between GH and PD, and .82 between PG and PD. A repeated disagreement was upon whether something was a behaviour or outcome of behaviour (e.g. calories, step count, body battery). Collaboratively it was agreed upon that all activity metrics such as steps, calories burned and heartrate (including active minutes) were behaviour, whereas body battery, stress scores, mood and training status were outcomes. Following this agreement, Cohen K = .91 between GH and PG, .97 in GH and PD, and .88 in PG and PD.

### 3.3 Behaviour change techniques

Across diary entries a total of 876 techniques were coded. Distributed over 17 BCTs; self-monitor behaviour (BCIO: 007024), attend to discrepancy between current behaviour and goal (BCIO: 007012), review behaviour goal plan (BCIO: 007299), self-monitor outcome of behaviour (BCIO: 007025), prompt immediate action (BCTO: 050992), provide feedback on behaviour (BCIO: 007023), provide feedback on outcome of behaviour (BCIO: 007027), provide biofeedback (BCIO: 007026), prompt intended action (BCTO: 007080), cue (BCTO: 007081), review behaviour goal (BCIO: 007011), protect time to perform behaviour (BCTO: 050993), facilitate alternative goal directed activity (BCIO: 007171), increase salience of behaviour (BCTO: 007175), set measurable behaviour goal (BCIO: 007300), action planning (BCIO: 007010), create a more pleasant environment (BCIO: 050981).

**Table 2.** BCTs present in diary entries.

| BCT | % (n) | Participant spread (N=21) |
|---|---|---|
| Self-monitor behaviour | 23.17% (203) | 21 |
| Attend to discrepancy between current behaviour and goal | 14.73% (129) | 19 |
| Review behaviour goal plan | 14.38% (126) | 19 |
| Self-monitor outcome of behaviour | 10.96% (96) | 19 |
| Prompt immediate action | 6.62% (58) | 13 |
| Feedback on behaviour | 6.62% (58) | 19 |
| Feedback on outcomes of behaviour | 5.48% (48) | 15 |
| Biofeedback | 4.22% (37) | 18 |
| Prompt intended action | 4.00% (35) | 12 |
| Cue | 3.77% (33) | 10 |
| Review behaviour goal | 2.74% (24) | 12 |
| Protect time to perform behaviour | .91% (8) | 4 |
| Facilitate alternative goal directed activity | .68% (6) | 1 |
| Increase salience of behaviour | .57% (5) | 3 |
| Set measurable behaviour goal | .57% (5) | 2 |
| Action planning | .23% (2) | 2 |
| Create a more pleasant environment | .11% (1) | 1 |

These 17 BCTs fall across five of the twenty BCT hierarchies; Goal directed (BCIO: 007001, n=6) Monitoring (BCIO: 007066, n=5), Increase awareness of behaviour (BCIO: 007173, n=2), Associative learning (BCIO: 007090, n=2), Restructure the environment (BCIO: 007150, n=2).

**Table 3.** BCT hierarchies present in diary entries.

| BCT category | Items within category |
|---|---|
| Goal directed | Attend to discrepancy between current behaviour and goal<br>Review behaviour goal plan<br>Review behaviour goal<br>Action planning<br>Facilitate alternative goal directed activity<br>Set measurable behaviour goal |
| Monitoring | Self-monitor-behaviour<br>Self monitor outcome of behaviour<br>Provide feedback on behaviour<br>Provide feedback on outcome of behaviour<br>Provide biofeedback |
| Increase awareness of behaviour | Prompt immediate action<br>Increase salience of behaviour |
| Associative learning | Prompt intended action<br>Cue |
| Restructure the environment | Protect time to behaviour behaviour<br>Create a more pleasant environment |

### 3.4 Behavioural outcomes

Outcomes were coded and inductively organised into categories by GH. Coding accuracy and category organisation was then checked by SJ. A total of 518 outcomes were coded from diary entries. These were organised into 10 categories, and 36 sub-categories.

The most common outcome smartwatch users reported was a change in physical activity (n=181, 34.94%), followed by exercise (n=101, 19.50%), rest (n=58, 11.20%), scheduling (n=56, 10.81%), calorie consumption (n=45, 8.69%), breaking off from a task (n=34, 6.56%), communication (n=25, 4.83%), water consumption (n=9, 1.74%), recording an activity (n=3, .58%), and hacking behaviour to gain reward (n=6, 1.11%).

**Table 4.** Behavioural outcomes reported in diary entries.

| Outcome | n | % of all | % in category | Ppt spread |
|---|---|---|---|---|
| **Physical activity (PA)** | **181** | **34.94%** |  | **19** |
| Engage in PA | 137 | 26.45% | 75.69% | 18 |
| PA duration - increase | 34 | 6.56 | 18.78 | 15 |
| PA duration - decrease | 1 | .19 | .55 | 1 |
| PA duration – prompt halfway | 4 | .77 | 2.21 | 2 |
| PA intensity - increase | 5 | .97 | 2.76 | 2 |
| **Exercise** | **101** | **19.50** |  | **20** |
| Engage in exercise | 32 | 6.18 | 31.68 | 12 |
| Exercise duration - increase | 11 | 2.12 | 10.89 | 7 |
| Exercise duration - decrease | 1 | .19 | .99 | 1 |
| Exercise duration – prompt halfway | 1 | .19 | .99 | 1 |
| Exercise intensity – increase | 32 | 6.18 | 31.68 | 14 |
| Exercise intensity – maintain goal | 15 | 2.90 | 14.85 | 7 |
| Exercise switching – higher intensity | 2 | .39 | 1.98 | 2 |
| Exercise switching – lower intensity | 7 | 1.35 | 6.93 | 6 |
| **Rest** | **58** | **11.20** |  | **15** |
| More sleep | 15 | 2.90 | 25.86 | 10 |
| From PA | 15 | 2.90 | 25.86 | 10 |
| From exercise | 14 | 2.70 | 24.14 | 7 |
| From social plans | 3 | .58 | 5.17 | 3 |
| From work | 1 | .19 | 1.72 | 1 |
| General | 10 | 1.93 | 17.24 | 6 |
| **Scheduling** | **56** | **10.81** |  | **15** |
| Alarm | 21 | 4.05 | 37.50 | 9 |
| Exercise prompts | 9 | 1.74 | 16.07 | 5 |
| Medication | 7 | 1.35 | 12.50 | 1 |
| Weather | 6 | 1.16 | 10.71 | 5 |
| Mindfulness | 4 | .77 | 7.14 | 3 |
| Calendar reminders | 3 | .58 | 5.36 | 2 |
| Lifestyle | 3 | .58 | 5.36 | 2 |
| Water consumption | 2 | .39 | 3.57 | 1 |
| Physical activity | 1 | .19 | 1.79 | 1 |
| **Calorie consumption** | **45** | **8.69** |  | **9** |
| Manage deficit | 23 | 4.44 | 51.11 | 6 |
| Increase consumption | 22 | 4.25 | 48.89 | 8 |
| **Communication** | **25** | **4.83** |  | **7** |
| Message | 17 | 3.28 | 68.00 | 5 |
| Call | 4 | .77 | 16.00 | 3 |
| Email | 2 | .39 | 8.00 | 2 |
| Not specified | 2 | .39 | 8.00 | 1 |
| **Water consumption - increase** | **9** | **1.74** |  | **5** |
| **Hacking behaviour to gain reward** | **6** | **1.16** |  | **1** |
| **Record activity** | **3** | **.58** |  | **1** |
| Physical activity | 2 | .39 | 66.67 | 1 |
| Hygiene | 1 | .19 | 33.33 | 1 |

#### 3.4.1 Physical activity

Physical activity was the most frequently reported outcome (n = 181; 34.94% of all outcomes), reported by 19 of 21 participants. Most often, WATs prompted participants engage in physical activity (n=137; 75.69% of physical activity outcomes; across 18 participants), for example *‘Took stairs up and down for my meeting on ground floor to add more in - saw current step count and aware no running tonight (P17).* WATs also increased the duration of activity (n=34; 18.78%; 15 participants); *‘Walked to the appointment and back, but noticing it wasn’t as long as expected, I did a couple laps around the park on my way back to get some more steps in’ (P10).* In fewer cases, WATs increased the intensity (n=5; .2.76%; across 2 participant) during physical activity, decreased physical activity duration decrease (n=1; .55%) or prompt users to turn around at a halfway point (n=4; 2.21%; across 2 participants); *told me I had hit 4k steps on my walk so far, which would mean by the time I’m home I’d be hitting around 8k steps (P21)*.

#### 3.4.2 Exercise

Exercise was the second most frequently reported outcome (n=101; 19.50% of all outcomes), reported by 20 of 21 participants. Most often, WATs prompted participants to engage in exercise (n=32, 31.68% of coding in category, across 12 participants) or increase their exercise intensity (n=32; 31.68% of exercise outcomes; across 14 participants), for example *‘Motivated me to go out for a run. I looked at my rings for the day and exercise was low’ (P9)* and *‘During this i was looking at calories to spur me on and also active minutes which were tallying up, it motivates me to push further (P16).* For some, WATs increased exercise duration (n=11; 10.89%; across 7 participants) and helped maintain performance at a set goal during exercise (n=15; 14.85%; across 7 participants); *‘Run in morning. I use pace and heart rate throughout on my watch and I try keep steady on targets’ (P1) and ‘Came to natural end at 6.8k so ran to round distance of 7k’ (P2).* While less common, WATs also changed the type of exercise completed, more often to a lower intensity (n=7; 6.93%; across 6 participants) than a higher intensity (n=2; 1.98%; across 2 participants); *‘During this i was looking at calories to spur me on and also active minutes which were tallying up, it motivates me to push further’ (P19)*.

#### 3.4.3 Rest

Rest was the third most often reported outcome category, reported 58 times (11.20% of all outcomes) by 15 of 21 participants. Most often, WATs prompted participants to get more sleep (n=15; 25.86%, across 10 participants) or rest from physical activity (n=15; 25.86%, across 10 participants); *‘Watch told me I had a stressful day, require 38 hours of recovery, and am overreaching. Body battery is also really low so i am going to bed early’ (P1).* WATs also led to participants resting from exercise plans (n=14; 24.15%, across 7 participants), or general, unspecified rest (n=10; 17.24%; across 6 participants); *‘Cancelled fitness class when my watch sent me daily energy stats (P4)* and ‘*Got the 8:40 summary of your day notification - this always appears but I often miss it - and it’s been a stressful and active day. Called this my invitation to flop and wrap up early’ (P18).* In fewer cases, participants reported resting from social plans (n=3; 5.17%, across 3 participants) and work (n=1; 1.72%); *‘Called in sick to work. Woke up feeling awful and saw energy levels were low’ (P2)*.

#### 3.4.4 Scheduling

Scheduling was reported 56 times cross the dataset (10.86% of all outcomes) and by 15 of 21 participants. Participants most often used their WAT’s alarm to schedule behaviour such as sleep or timers (n=21; 37.50% of scheduling outcomes; across 9 participants); *‘Timer set for 1 hour - I call this my power hour’ (P6)*. WATs also prompted participants to schedule exercise prompts (n=9; 16.07%; across 5 participants), take medication (n=7; 12.50%; across 1 participant), and plan around the weather (n=6; 10.71%; across 6 participants); *‘My smartwatch reminded me to take my contraceptive pill, which made me go upstairs and take it’ (P12)*. Less commonly, WATs were used for mindfulness sessions (n=4; 7.41, across 1 participant), calendar appointments (n=3; 5.36%; across 2 participants), lifestyle scheduling (n=3; 5.36%; across 2 participants), prompting water consumption (n=2; 3.579%, across 1 participant), and physical activity (n=1, 1.79%, across 1 participant); *An alert reminded me to send a happy birthday message to my friend’ (P4), ‘Did a mindfulness task on watch. I try do them once a week minimum and it reminds me if I’ve not done one for a while’ (P3), ‘My watch told me the sunsets at 3:50pm tonight and I’ll be walking the dog alone, so I am going to walk at 11am and 3pm instead of 1pm and after 5pm’ (P18)*.

#### 3.4.5 Calorie consumption

Calorie consumption was reported as an outcome 45 times (8.69% of all outcomes) by 9 of 21 participants. Just over half of calorie consumption codes related to participants intentionally using their WAT to remain in a deficit (n=23, 51.11%, across 6 participants), for example *‘Aware I have a low activity day so I ate a standard portion of food instead of getting extra’ (P17)* and *‘It’s a rest day for me and I’m on a calorie deficit so I had a look at what calories I burn on these days and then decide my lunch’ (P10).* Just under half of calorie consumption codes were around an increase of calorie consumption after seeing energy expenditure (n=22, 48.89%, across 8 participants); *‘Ate a double breakfast after seeing the effort of my run’ (P14)* and *When I got in I then looked at calories to check I’d had enough. Ate a bigger meal following’ (P17)*.

#### 3.4.6 Breaking off from task

Participants reported breaking off from a task 34 times (6.56% of all outcomes). This was across 11 participants. Here, a WAT prompt led participants to stop what they were doing, for example

#### 3.4.7 Communication

Communication was reported 25 times (4.83% of all outcomes), reported by 7 of 21 participants. Communication was most often by messaging (n=17, 68.00%, across 5 participants), but some also reported answering phone calls (n=4, 16.00%, across 3 participants) or emails (n=2, 8.00%, across 2 participants. One participant reported communication but did not specify the type (n=2, 8.00%); *‘Notification came through so I checked via my watch’ (P3)*.

#### 3.4.8 Water consumption

Water consumption was reported in 9 outcomes (1.74% of all outcomes), across 5 participants. In all cases, a WAT prompted participants to increase their water intake, for example *‘I always look at the report I get after working out and focus on water lost to make sure I’m drinking enough to compensate for sweat’ (P10) and ‘Watch said I’d sweated out 600ml of water on the run so I try catch up on that’ (P6)*.

#### 3.4.9 Hacking behaviour to gain reward

Hacking behaviour to gain reward was reported 6 times (1.16% of all outcomes), across 1 participant only. In all cases, this participant hacked the WAT to meet their stand goal without completing the intended behaviour, for example *‘Felt the need to move my arm to close the ring for the hour but unable to move around because I was in a meeting. Stand notification prompted this’ (P9) and ‘In a meeting so I waved my arm off camera’ (P9)*.

#### 3.4.10 Recording an activity

Recording an activity was reported in 3 outcomes (1.16% of all outcomes), across only 1 participant. Twice this prompted recording physical activity (n=2, 66.67% of recording outcomes), for example *‘Prompted me to track my walk and made me want to carry on so I could see better results. Can see progress live, steps taken, calories burned, and how long I’ve walked for’ (P3).* In one case, the WAT was used to record hygiene behaviour (n=1; 33.33%); *‘Notification popped up while I was washing my hands - it automatically started a countdown’ (P3)*.

### 3.5 BCT and outcomes co-occurrence

Table 5 shows the BCTs co-occurring with each outcome category. Percentages are the share of all BCTs co-occurring with that category.

**Table 5.** Behavioural outcomes co-occurring with BCTs in diary entries.

| Outcome | BCT | n | % within outcome category |
|---|---|---|---|
| **Physical activity** | Attend to discrepancy between current behaviour and goal | 112 | 31.37 |
|  | Self-monitor behaviour | 111 | 31.09 |
|  | Review behaviour goal plan | 71 | 19.89 |
|  | Prompt immediate action | 27 | 7.56 |
|  | Self-monitor outcome of behaviour | 9 | 2.52 |
|  | Review behaviour goal | 9 | 2.52 |
|  | Increase salience of behaviour | 4 | 1.12 |
|  | Biofeedback | 4 | 1.12 |
|  | Prompt intended action | 3 | .84 |
|  | Feedback on behaviour | 3 | .84 |
|  | Set measurable behaviour goal | 2 | .56 |
|  | Cue | 1 | .28 |
|  | Feedback on outcomes of behaviour | 1 | .28 |
| **Exercise** | Self-monitor behaviour | 53 | 28.65 |
|  | Biofeedback | 31 | 16.76 |
|  | Self-monitor outcome of behaviour | 30 | 16.22 |
|  | Review behaviour goal plan | 24 | 12.97 |
|  | Attend to discrepancy between current behaviour and goal | 24 | 12.97 |
|  | Feedback on outcome of behaviour | 7 | 3.78 |
|  | Feedback on behaviour | 5 | 2.70 |
|  | Review behaviour goal | 3 | 1.62 |
|  | Prompt intended action | 2 | 1.08 |
|  | Set measurable behaviour goal | 1 | .54 |
|  | Action planning | 1 | .54 |
|  | Facilitate alternative goal directed activity | 1 | .54 |
|  | Create a more pleasant environment | 1 | .54 |
|  | Prompt immediate action | 1 | .54 |
|  | Increase salience of behaviour | 1 | .54 |
| **Rest** | Feedback on outcome of behaviour | 20 | 21.28 |
|  | Self-monitor outcome of behaviour | 20 | 21.28 |
|  | Feedback on behaviour | 16 | 17.02 |
|  | Review behaviour goal plan | 12 | 12.77 |
|  | Review behaviour goal | 12 | 12.77 |
|  | Self-monitor behaviour | 6 | 6.38 |
|  | Prompt intended action | 3 | 3.19 |
|  | Set measurable behaviour goal | 2 | 2.13 |
|  | Attend to discrepancy between current behaviour and goal | 2 | 2.13 |
|  | Protect time to perform behaviour | 1 | 1.06 |
| **Scheduling** | Prompt intended action | 25 | 36.23 |
|  | Prompt immediate action | 13 | 18.84 |
|  | Review behaviour goal plan | 8 | 11.59 |
|  | Protect time to perform behaviour | 7 | 10.14 |
|  | Cue | 5 | 7.25 |
|  | Feedback on behaviour | 3 | 4.35 |
|  | Self-monitor behaviour | 2 | 2.90 |
|  | Self-monitor outcome of behaviour | 2 | 2.90 |
|  | Action planning | 1 | 1.45 |
|  | Feedback on outcome of behaviour | 1 | 1.45 |
|  | Review behaviour goal | 1 | 1.45 |
|  | Set measurable behaviour goal | 1 | 1.45 |
| **Calorie consumption** | Self-monitor outcome of behaviour | 29 | 46.03 |
|  | Review behaviour goal plan | 15 | 23.81 |
|  | Self-monitor behaviour | 13 | 20.63 |
|  | Feedback on outcome of behaviour | 2 | 3.17 |
|  | Prompt intended action | 1 | 1.59 |
|  | Prompt immediate action | 1 | 1.59 |
|  | Feedback on behaviour | 1 | 1.59 |
|  | Review behaviour goal | 1 | 1.59 |
| **Break off from task** | Prompt immediate action | 30 | 73.17 |
|  | Attend to discrepancy between current behaviour and goal | 4 | 9.76 |
|  | Self-monitor behaviour | 2 | 4.88 |
|  | Prompt intended action | 1 | 2.44 |
|  | Feedback on outcome of behaviour | 1 | 2.44 |
|  | Cue | 1 | 2.44 |
|  | Feedback on behaviour | 1 | 2.44 |
|  | Review behaviour goal plan | 1 | 2.44 |
| **Communication** | Cue | 25 | 100.00 |
| **Water consumption** | Feedback on outcome of behaviour | 3 | 21.43 |
|  | Self-monitor outcome of behaviour | 3 | 21.43 |
|  | Self-monitor behaviour | 3 | 21.43 |
|  | Review behaviour goal plan | 2 | 14.29 |
|  | Prompt intended action | 1 | 7.14 |
|  | Prompt immediate action | 1 | 7.14 |
|  | Biofeedback | 1 | 7.14 |
| **Hacking behaviour to gain reward** | Prompt immediate action | 5 | 45.45 |
|  | Facilitate alternative goal directed activity | 5 | 45.45 |
|  | Review behaviour goal plan | 1 | 9.09 |
| **Record activity** | Self-monitor behaviour | 2 | 40.00 |
|  | Prompt intended action | 1 | 20.00 |
|  | Protect time to perform behaviour | 1 | 20.00 |
|  | Self-monitor outcome of behaviour | 1 | 20.00 |

Physical activity outcomes most often co-occurred with attend to discrepancy between current behaviour and goal (n=112, 31.37%), followed by self-monitor behaviour (n=111, 31.09%; 17 participants), and review behaviour goal plan (n=71, 19.89%; 17 participants). Exercise outcomes most often co-occurred with self-monitor behaviour (n=53, 28.65%), followed by biofeedback (n=31, 16.76%) and self-monitor outcomes of behaviour (n=30, 16.22%).

Rest most often co-occurred with feedback on outcomes of behaviour (n=20, 21.28%), followed by self-monitor outcomes of behaviour (n=20, 21.28%), and feedback on behaviour (n=16, 17.02%). Scheduling most often co-occurred with prompt intended action (n=25, 36.23%), followed by prompt immediate action (n=13, 18.84%), and review behaviour goal plan (n=8, 11.59). Calorie consumption most often co-occurred with self-monitor outcomes of behaviour (n=29, 46.03%), followed by review behaviour goal plan (n=15, 23.81), and self-monitor behaviour (n=13, 20.62%). For all breakdowns of BCT outcome co-occurrence see Table 5. For an illustration of this co-occurrence, see Table 6.

**Table 6.** Heat map of behavioural outcomes co-occurring with BCTs.

| Percentage of BCT coded in outcome category | Physical activity | Exercise | Rest | Scheduling | Calorie Consumption | Break off from task | Communication | Water consumption | Hack behaviour | Record activity |
|---|---|---|---|---|---|---|---|---|---|---|
| Self monitor behaviour | 31.09 | 28.66 | 6.38 | 2.90 | 20.63 | 4.88 |  | 21.43 |  | 40.00 |
| Attend to discrepancy | 31.37 | 12.97 | 2.13 |  |  | 9.76 |  |  |  |  |
| Review behaviour goal plan | 19.89 | 12.97 | 12.77 | 11.59 | 23.81 | 2.44 |  | 14.29 | 9.09 |  |
| Self-monitor outcome | 2.52 | 16.22 | 21.28 | 2.90 | 46.03 |  |  | 21.43 |  | 20.00 |
| Prompt immediate action | 7.56 | .54 |  | 18.84 | 1.59 | 73.17 |  | 7.14 | 45.45 |  |
| Prompt intended action | .84 | 1.08 | 3.19 | 36.23 | 1.59 | 2.44 |  | 7.14 |  | 20.00 |
| Biofeedback | 1.12 | 16.76 |  |  |  |  |  | 7.14 |  |  |
| Feedback on outcomes | .28 | 3.78 | 21.28 | 1.45 | 3.17 | 2.44 |  | 21.43 |  |  |
| Cue | .28 |  |  | 7.25 |  | 2.44 | 100.00 |  |  |  |
| Feedback on behaviour | .84 | 2.70 | 17.02 | 4.35 | 1.59 | 2.44 |  |  |  |  |
| Review behaviour goal | 2.52 | 1.62 | 12.77 | 1.45 | 1.59 |  |  |  |  |  |
| Protect time to perform behaviour |  |  | 1.06 | 10.14 |  |  |  |  |  | 20.00 |
| Set measurable behaviour goal | .56 | .54 | 2.13 | 1.45 |  |  |  |  |  |  |
| Facilitate alternative goal directed activity |  | .54 |  |  |  |  |  |  | 45.45 |  |
| Increase salience of behaviour | 1.12 | .54 |  |  |  |  |  |  |  |  |
| Action planning |  | .54 | 1.45 |  |  |  |  |  |  |  |
| Create a more pleasant environment |  | .54 |  |  |  |  |  |  |  |  |

Given the increasing aim of physical activity and exercise promotion from WATs, and the opposite directions within categories, these categories were examined at sub-category level.

Engaging in physical activity most often co-occurred with attend to discrepancy between current behaviour and goal (n=81, 31.64%), followed by self-monitor behaviour (n=74, 28.91%) and review behaviour goal plan (n=48, 18.75%), and prompt immediate action (n=27, 10.55%). Increased physical activity duration showed a similar pattern, led by self-monitor behaviour (n=28, 35.44%), followed by attend to discrepancy between current behaviour and goal (n=25, 31.65%), and review behaviour goal plan (n=20, 25.32%). Increasing physical activity performance most often co-occurred with self-monitor behaviour (n=5, 45.45%), followed by biofeedback (n=3, 27.27%). Decreased physical activity duration co-occurred 100.00% of the time with self-monitor behaviour, however this was only reported once. Promoting the halfway point in physical activity co-occurred with attend to discrepancy between current behaviour and goal (n=4, 40.00%), followed by self-monitor behaviour (n=3, 30.00%), review behaviour goal plan (n=2, 20.00%), and feedback on behaviour (n=1, 10.00%). See Table 7 for all co-occurrences.

**Table 7.**
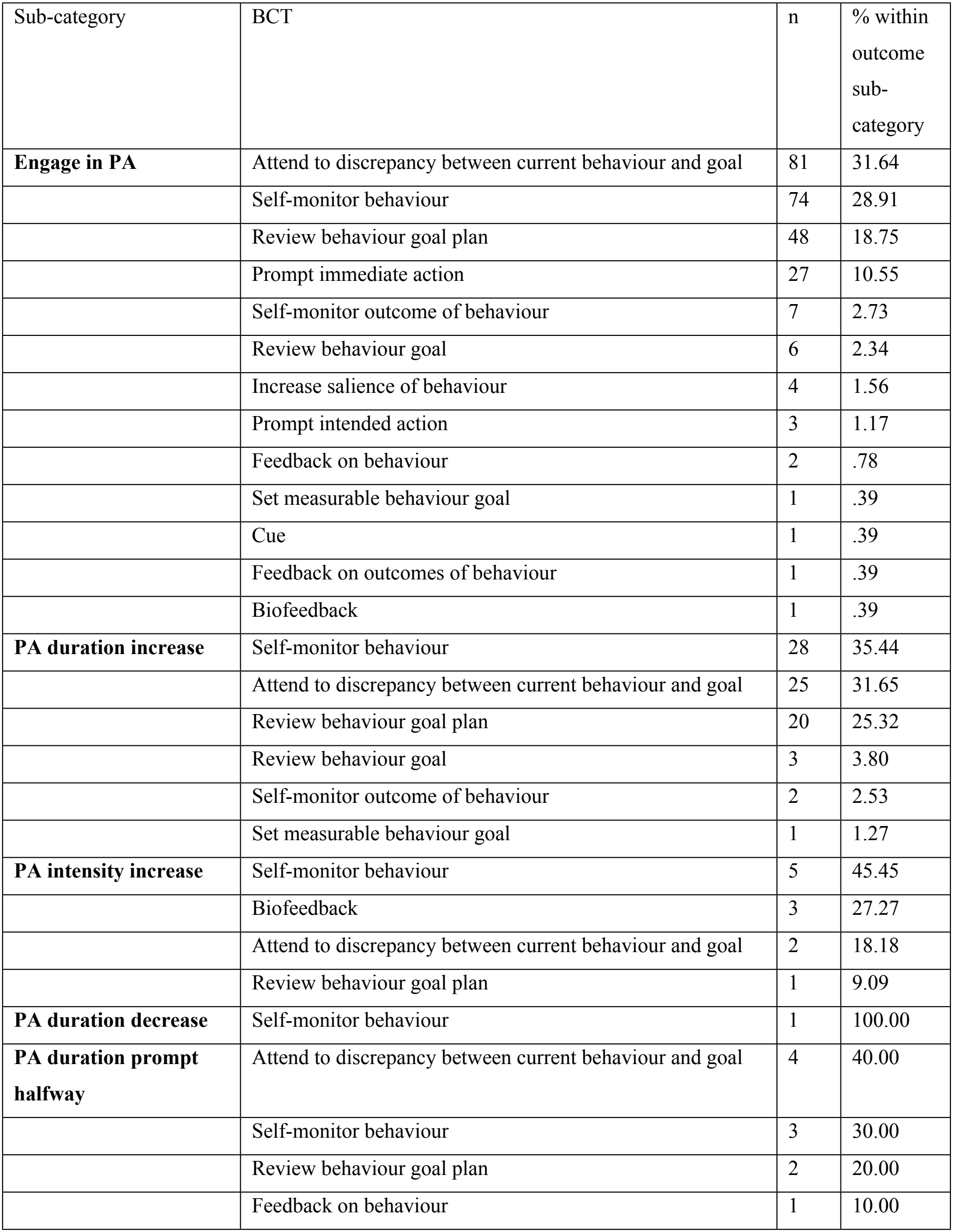
Physical activity sub-category outcomes co-occurring with BCTs in diary entries.

| Sub-category | BCT | n | % within outcome sub-category |
|---|---|---|---|
| **Engage in PA** | Attend to discrepancy between current behaviour and goal | 81 | 31.64 |
|  | Self-monitor behaviour | 74 | 28.91 |
|  | Review behaviour goal plan | 48 | 18.75 |
|  | Prompt immediate action | 27 | 10.55 |
|  | Self-monitor outcome of behaviour | 7 | 2.73 |
|  | Review behaviour goal | 6 | 2.34 |
|  | Increase salience of behaviour | 4 | 1.56 |
|  | Prompt intended action | 3 | 1.17 |
|  | Feedback on behaviour | 2 | .78 |
|  | Set measurable behaviour goal | 1 | .39 |
|  | Cue | 1 | .39 |
|  | Feedback on outcomes of behaviour | 1 | .39 |
|  | Biofeedback | 1 | .39 |
| **PA duration increase** | Self-monitor behaviour | 28 | 35.44 |
|  | Attend to discrepancy between current behaviour and goal | 25 | 31.65 |
|  | Review behaviour goal plan | 20 | 25.32 |
|  | Review behaviour goal | 3 | 3.80 |
|  | Self-monitor outcome of behaviour | 2 | 2.53 |
|  | Set measurable behaviour goal | 1 | 1.27 |
| **PA intensity increase** | Self-monitor behaviour | 5 | 45.45 |
|  | Biofeedback | 3 | 27.27 |
|  | Attend to discrepancy between current behaviour and goal | 2 | 18.18 |
|  | Review behaviour goal plan | 1 | 9.09 |
| **PA duration decrease** | Self-monitor behaviour | 1 | 100.00 |
| **PA duration prompt halfway** | Attend to discrepancy between current behaviour and goal | 4 | 40.00 |
|  | Self-monitor behaviour | 3 | 30.00 |
|  | Review behaviour goal plan | 2 | 20.00 |
|  | Feedback on behaviour | 1 | 10.00 |

Engaging in exercise most often co-occurring with review behaviour goal plan (n=13, 24.53%), followed by self-monitor outcome of behaviour (n=9, 16.98%), attend to discrepancy between current behaviour and goal (n=8, 15.09%), self-monitor behaviour (n=8, 15.09%) and feedback on outcomes of behaviour (n=7, 13.21%). Increasing exercise intensity and maintaining an intensity goal shared the same leading BCTs of self-monitor behaviour (n=21, 33.87% and n=13, 39.39%) and biofeedback (n=20, 32.26% and n=11, 33.33%). Increasing exercise duration most often co-occurred with self-monitor behaviour (n=7, 38.89%), followed by self-monitor outcome of behaviour (n=4, 22.22%), attend to discrepancy between current behaviour and goal (n=3, 16.67%) and review behaviour goal plan (n=3, 16,67%). Switching to lower intensity exercise co-occurred most often with self-monitor outcome of behaviour, self-monitor behaviour and review behaviour goal plan (n=3, 23.08% each), followed by feedback on behaviour (n=2, 15.38%). Switching to higher intensity exercise most often occurred with review behaviour goal plan (n=2, 50.00%), followed by self-monitor outcome of behaviour and attend to discrepancy between current behaviour and goal (n=1, 25.00% each). Finally, decrease in exercise duration only co-occurred with review behaviour goal plan, and prompt the halfway point in exercise duration only co-occurred with self-monitor behaviour, however these were only coded once. See Table 8 for all co-occurrences.

**Table 8.** Exercise sub-category outcomes co-occurring with BCTs in diary entries.

| Sub-category | BCT | n | % within outcome sub-category |
|---|---|---|---|
| **Engage in exercise** | Review behaviour goal plan | 13 | 24.53 |
|  | Self-monitor outcomes of behaviour | 9 | 16.98 |
|  | Attend to discrepancy between current behaviour and goal | 8 | 15.09 |
|  | Self-monitor behaviour | 8 | 15.09 |
|  | Feedback on outcomes of behaviour | 7 | 13.21 |
|  | Review behaviour goal | 2 | 3.77 |
|  | Action planning | 1 | 1.89 |
|  | Facilitate alternative goal directed activity | 1 | 1.89 |
|  | Prompt immediate action | 1 | 1.89 |
|  | Prompt intended action | 1 | 1.89 |
|  | Increase salience of behaviour | 1 | 1.89 |
|  | Feedback on behaviour | 1 | 1.89 |
| **Exercise intensity increase** | Self-monitor behaviour | 21 | 33.87 |
|  | Biofeedback | 20 | 32.26 |
|  | Self-monitor outcome of behaviour | 13 | 20.97 |
|  | Attend to discrepancy between current behaviour and goal | 15 | 8.06 |
|  | Create a more pleasant environment | 1 | 1.61 |
|  | Review behaviour goal plan | 1 | 1.61 |
|  | Feedback on behaviour | 1 | 1.61 |
| **Exercise intensity maintain goal** | Self-monitor behaviour | 13 | 39.39 |
|  | Biofeedback | 11 | 33.33 |
|  | Attend to discrepancy between current behaviour and goal | 6 | 18.18 |
|  | Prompt intended action | 1 | 3.03 |
|  | Review behaviour goal plan | 1 | 3.03 |
|  | Feedback on behaviour | 1 | 3.03 |
| **Exercise duration increase** | Self-monitor behaviour | 7 | 38.89 |
|  | Self-monitor outcome of behaviour | 4 | 22.22 |
|  | Attend to discrepancy between current behaviour and goal | 3 | 16.67 |
|  | Review behaviour goal plan | 3 | 16.67 |
|  | Set measurable behaviour goal | 1 | 5.56 |
| **Exercise switching lower intensity** | Self-monitor outcome of behaviour | 3 | 23.08 |
|  | Self-monitor behaviour | 3 | 23.08 |
|  | Review behaviour goal plan | 3 | 23.08 |
|  | Feedback on behaviour | 2 | 15.38 |
|  | Review behaviour goal | 1 | 7.69 |
|  | Attend to discrepancy between current behaviour and goal | 1 | 7.69 |
| **Exercise switching higher intensity** | Review behaviour goal plan | 2 | 50.00 |
|  | Self-monitor outcome of behaviour | 1 | 25.00 |
|  | Attend to discrepancy between current behaviour and goal | 1 | 25.00 |
| **Exercise duration decrease** | Review behaviour goal plan | 1 | 100.00 |
| **Exercise duration prompt halfway** | Self-monitor behaviour | 1 | 100.00 |

## 4. Discussion

### 4.1 Summary

This study aimed to identify the BCTs WAT users experience over a seven-day period, the behavioural outcomes they prompt, and how these outcomes and BCTs co-occur. A total of 876 BCTs were coded across 17 BCTs from five BCTO groups, with monitoring and goal directed BCTs most present.

Participants reported 518 behavioural outcomes across 10 categories, with physical activity and exercise accounting for just over half. Review behaviour goal plan, self-monitor behaviour, and attend to discrepancy between current behaviour and goal most often co-occurred with engaging with or increasing duration or intensity of physical activity and exercise.

### 4.2 Existing literature

To our knowledge, no study has used the BCTO to examine WATs, which limits direct comparison. Nevertheless, the BCTs participants reported broadly mirrored those identified in content analyses of WATs using the BCTTv1, with monitoring and feedback techniques commonly reported [21–23]. Examining BCTs from the user’s perspective, however, revealed differences in how these techniques were used. Self-monitoring of behaviour was the most frequently coded BCT (n=203, 23.17%) and the only BCT reported by all 21 participants, whereas feedback on behaviour, commonly identified as a core WAT feature, was coded less often (n=58, 6.62%). Participants more often described actively checking their data than passively receiving it. While goal setting (behaviour) is among the most commonly identified BCTs in WAT content analyses [21–23] and was rated highly by users in Dunn and Robertson-Wilson [27], participants rarely described setting goals (set measurable behaviour goal, n=5, 0.57%) in the current study. Instead, they worked with goals already set by their WATs such as step count set based on established recommendations or algorithmically from existing activity rates, attending to discrepancies between their current behaviour and goal (n=129, 14.73%) and reviewing their plans to meet them (n=126, 14.38%). Together, these findings suggest that while devices set goals and provide data, much of the behaviour change activity around WATs is enacted by users rather than automatically delivered by devices.

WATs are typically positioned as tools to increase physical activity, yet participants in the current study also often used them to rest or reduce energy expenditure. For example, self-monitoring of behaviour was the leading BCTs both when participants increased physical activity duration and decreased physical activity duration. The direction of behaviour therefore depended on what the data showed and a user’s interpretation of it, rather than the BCT itself. Rest made up a large proportion of outcomes (n=58, 11.20%), including users getting more sleep and resting from exercise or physical activity. Therefore, WATs supported decisions about when not to exercise as well as when to do more; something that has not been reported in existing literature. These findings paint a more positive image of WATs than previous literature [15,35] in which userGluchowski feeling pressured to meet WAT targets.

Not all outcomes were activity related. Many participants reported using their WATs for scheduling and communication purposes, suggesting they are not only activity devices, but organisation tools. Water and calorie consumption were also reported outcomes. Some participants reported fuelling for training, such as matching intake to the energy burned during runs or cycles, whereas others reported using WAT data to justify a treat or a larger meal. This reflects compensatory health beliefs, whereby the negative effects of an unhealthy behaviour are believed to be neutralised by a healthy one [36,37]. By reporting calories burned from activity, WATs may strengthen such beliefs and therefore reinforce the quantified self mindset [35]. However, some participants reported using their WAT as a tool to maintain a calorie deficit and, in turn, lose weight; a scenario where the quantified self may benefit long-term health risks.

Although, the accuracy of data accuracy can be questioned with a recent article reporting that common smartwatches overestimated physical activity energy expenditure [38], with accuracies varying across brands and increasing alongside user adiposity. Therefore, the potential benefits of this quantification for weight loss may depend on WAT brand, a user’s body profile, and their placed trust in these estimations.

Behaviour was also shaped around the metric rather than the health goal behind it. Participants extended a run from 6.8k to 7k (P2) or completed an extra set *“to round my calories up to 200 as I don’t like finishing on an odd figure”* (P8), consistent with evidence that round numbers act as reference points people work to reach via bunching during exercise [39]. One participant tricked the device to meet their stand goal by moving their arm while seated (n=6), meeting the goal without the gaining the behavioural benefits it was intended for. This may support the idea that some users feel pressure to complete WAT-assigned goals, placing more importance over WAT reward over the activity itself [15,35].

### 4.3 Strengths, limitations, and implications

A key strength of this study is its focus on everyday WAT use rather than structured interventions. Diaries captured behaviours as experienced by users, rather than relying on researcher-coded device features or retrospective ratings. BCTs were coded independently by three trained coders using the BCTO, and the granularity of the BCTO allowed for distinctions in coding that earlier taxonomies could not capture.

From these findings, designers should consider how calorie data, round-number displays and step-based goals may encourage compensatory eating, behaviour shaped around the metric, or the displacement of other recommended activity. Although, identical BCTs often lead to opposite outcomes, meaning it is not only about the BCT used, and instead, the message within this data. WATs are increasingly recommended as health promotion tools, and the NHS 10 Year Plan commits to making wearables a standard part of ill-health prevention by 2035 [4], yet there is little guidance on how they should be used. Those recommending WATs should recognise that their outcomes extend beyond physical activity, to eating, rest, scheduling and communication. Guidance on recommended use, including when to rely on device data versus bodily cues and how to interpret data within the context of your own life, may help users gain the benefits of WATs while limiting unintended outcomes.

Several limitations should be noted. First, the sample was small, mostly female, and White British meaning that findings may not reflect the experiences of all WAT users. Although this diary method generated rich data supporting the study’s information power. Only 21 of the 39 participants who were initially sent diary sheets returned them. This may reflect that completing these diary entries was a high effort task, and that future research completing numerous entries over a longer period should consider participant reimbursement. While a range of responses were collected from the 21 participants, a high level of motivation and perseverance was likely in these people, which could also reflect their discipline in other areas such as exercise. Additionally, completing a diary may have prompted reflection on WAT use that would otherwise be automatic, increasing awareness of and potentially changing health behaviour. Finally, participants used a range of devices with different features, such as sweat loss estimates and training status, so not all BCTs and outcomes were available to all participants, which limits comparisons of frequency across the sample.

Future research should examine these BCT and outcome patterns in a larger and more diverse sample, ideally combining diaries or ecological momentary assessment with device usage data, to test whether the patterns identified here hold over time. Additionally, WAT features seem to have diverse, sometimes opposing, outcomes on users. Our next study will be asking what does, or does not, work for whom, under what conditions, and why via realist evaluation, which may allow further insight into types of users and the mechanisms behind different behavioural outcomes.

## 5. Conclusion

This study examined the BCTs WAT users experience in everyday use and the behaviours these prompt. WATs shaped more than physical activity, influencing users’ rest, eating, scheduling and communication. Self-monitoring and goal directed BCTs were most commonly reported, with users actively checking their data and working with goals set by their devices rather than setting their own, suggesting that behaviour change is enacted by users and facilitated by devices. The same BCTs co-occurred with both increases and reductions in activity, indicating that outcomes depend less on the BCT itself than on what the data shows and how users interpret it. WATs also prompted potentially counterproductive behavioural outcomes, including compensatory eating and behaviour shaped around device metrics. Guidance on recommended WAT use, alongside understanding individual differences in users, would be beneficial for future research and should be seen as necessary before large scale roll out of these devices as healthcare tools.

## Data Availability

An excel file of coded BCTs and outcomes will be uploaded to Figshare once the paper is accepted.

